# Processing Pipelines for Tracking Longitudinal [^18^F]-FDG PET Decline in Neurodegenerative Dementias

**DOI:** 10.64898/2026.12.07.26369791

**Authors:** Elijah Mak, Christopher G. Schwarz, Emily Gallmetzer, Scott A. Przybelski, Matthew L. Senjem, Prashanthi Vemuri, Clifford R. Jack, Jonathan Graff-Radford, Ronald C. Petersen, Val J. Lowe, Bradley F. Boeve, Kejal Kantarci

## Abstract

**BACKGROUND:** Longitudinal imaging pipelines may process each scan independently or incorporate information across multiple serial examinations to reduce visit-by-visit variability. Such a distinction may be important for FDG-PET, where longitudinal changes could be small relative to between-participant differences and may be sensitive to variation introduced throughout the preprocessing pipeline. Here, we compared cross-sectional and longitudinal pipelines of FreeSurfer and the Mayo Clinic Adult Lifespan Template (MCALT) Pipeline for regional FDG-PET quantification.

**METHODS:** The cohort included 396 participants across cognitively unimpaired (CU), prodromal, and dementia stages of Alzheimer’s disease (AD) and dementia with Lewy bodies (DLB). Serial MRI and FDG-PET examinations were processed using cross-sectional and longitudinal FreeSurfer and MCALT pipelines. MCALT Longitudinal uses participant-specific MRI and PET templates, whereas FreeSurfer Longitudinal stabilizes the anatomical reconstruction while registering PET independently to each visit. Pons-normalized SUVRs were quantified across 74 regions from the Desikan-Killiany-Tourville atlas. Within the CU group, we evaluated cross-pipeline agreement in regional SUVRs and estimated longitudinal variance components and relative sample-size requirements using linear mixed-effects models (LMEs) with 1,000 participant-level bootstrap replicates. Cross-pipeline consistency of longitudinal effects was evaluated in the AD and DLB spectra using region-wise LMEs of group-by-time interactions with false discovery rate (FDR) correction.

**RESULTS:** Regional SUVRs were highly correlated across all six pipeline pairs (pooled r = 0.975–0.999), and subject-specific regional slopes were also strongly correlated (median ROI-level r = 0.915–0.989). MCALT Longitudinal had the lowest residual variance (9.0–16.1% lower than the other three pipelines), with the other pipelines estimated to require 9.2–19.3% more participants for a three-visit, 24-month design. In contrast, FreeSurfer Longitudinal and Cross-sectional had similar precision metrics. Patterns of disease-related group-by-time effects were strongly concordant across pipelines, particularly in the AD spectrum (66/74 regions FDR q<0.05 with all four pipelines; Jaccard index = 0.968). Pipeline differences were more apparent for weaker contrasts such as the DLB spectrum (28–36/74 regions, FDR q<0.05; Jaccard index = 0.730) and MCI-LB (0–3/74 regions; Jaccard index = 0.389), though the underlying regional effect estimates remained strongly correlated.

**DISCUSSION:** All pipelines produced highly concordant regional FDG measurements at both the regional SUVR and participant-specific slope levels, and our choice of pipeline had little impact on detecting robust and widespread FDG decline such as those seen in the AD spectrum. MCALT Longitudinal pipeline produced lower measurement variability and correspondingly lower estimated sample-size requirements than the other three pipelines, whereas FreeSurfer Longitudinal showed no clear precision advantage over FreeSurfer Cross-sectional in this implementation. Pipeline-related differences were more consequential for subtler, more spatially restricted effects such as those in DLB and MCI-LB.

## INTRODUCTION

[^18^F]Fluorodeoxyglucose positron emission tomography (FDG-PET) provides an in vivo measure of regional cerebral glucose metabolism and is sensitive to the functional consequences of neurodegeneration (Minoshima et al., 2022; Thientunyakit et al., 2025). Alzheimer’s disease (AD) and dementia with Lewy bodies (DLB) are the two most common neurodegenerative dementias in later life and frequently overlap neuropathologically. Concomitant Alzheimer disease neuropathologic change is commonly observed in DLB, while Lewy body (α-synuclein) co-pathology is also common in AD (Almeida et al., 2025; Armstrong et al., 1998; Irwin & Hurtig, 2018; Robinson et al., 2018; Tosun et al., 2024; Uchikado et al., 2006). FDG-PET demonstrates characteristic patterns of metabolic dysfunction across these disorders: AD predominantly involves temporoparietal and posterior cingulate regions, whereas DLB more prominently involves the occipital cortex, often with relative preservation of posterior cingulate metabolism. Serial FDG-PET studies have demonstrated progressive parietal, temporal, frontal, and posterior cingulate decline in AD, with regional FDG change proposed as a potential treatment-trial outcome (Alexander et al., 2002; Skyles et al., 2026). Hypometabolism trajectories also differ across AD phenotypes (Groot et al., 2021). Across the Lewy body disease continuum, progressive metabolic decline has been observed as early as isolated REM sleep behavior disorder (iRBD) ((Fujishiro et al., 2010) and from the mild cognitive impairment with Lewy bodies (MCI-LB) stage onward, faster metabolic decline parallels worsening clinical severity (Ferreira et al., 2025). A recent systematic review of longitudinal biomarkers in DLB identified FDG-PET as one of the few modalities whose longitudinal change tracks clinical progression (van Alphen et al., 2026). Together, these findings support the use of FDG-PET to characterize longitudinal metabolic change across the AD and DLB spectra including prodromal disease.

The sensitivity of FDG-PET to metabolic progression motivated its evaluation as a longitudinal outcome measure in AD and its subsequent use as a primary imaging endpoint in therapeutic trials (Alexander et al., 2002; Matthews et al., 2021; Tzimopoulou et al., 2010; van Dyck et al., 2019). More recently, FDG-PET has been formally proposed as a progression outcome measure for clinical trials in prodromal DLB (Lichter & Hershey, 2023). Nevertheless its ultimate usefulness as an outcome measure will depend on whether it is able to reliably measure within-person changes that may be smaller than differences between individuals. These estimates can be affected by several parameters, including but not limited to variability in image registration, anatomical segmentation, atlas placement, tissue masking, reference-region definition, interpolation methods as well as partial-volume effects.

How serial examinations are processed may therefore influence estimates of metabolic change. One commonly adopted approach in longitudinal FDG-PET studies is to process each PET examination independently and then estimate change over time from the resulting measurements (Ferreira et al., 2025; Groot et al., 2021; Landau et al., 2011). With this approach, processing errors can vary between visits and add to uncertainty in longitudinal estimates (Bollack et al., 2023). Other methods leverage information across scans to improve the consistency of image alignment and placement of anatomical ROIs within a participant. For example, Gray et al. (2012) propagated baseline anatomical segmentations into follow-up MRI space rather than independently segmenting each examination (Gray et al., 2012). However, approaches that use one examination as the reference point for subsequent time points are temporally asymmetric (Reuter & Fischl, 2011). These concerns motivated longitudinal approaches that incorporate information across examinations while treating all time points symmetrically, for example through the use of unbiased within-subject templates (Reuter et al., 2012). In structural MRI studies, such longitudinal preprocessing has consistently improved measurement precision relative to cross-sectional processing, including lower residual variability and better discrimination of cortical-thickness change, higher test–retest reliability across cortical and subcortical measures, and substantial improvements in precision for AD-relevant morphometric measures in older adults (Hedges et al., 2022; Rusinek et al., 2026; Tustison et al., 2019).

Longitudinal processing has also been investigated for PET quantification. One class of approaches uses unbiased or midpoint structural MRI templates to provide a common anatomical space for comparing serial PET measurements, applied to longitudinal amyloid PET (Farrell et al., 2018; Mak et al., 2019) and flortaucipir PET (Harrison et al., 2019; Smith et al., 2020). Longitudinal amyloid-PET studies have used within-subject mean PET images as common registration target (Kemppainen et al., 2014; Villain et al., 2012). Multimodal longitudinal approaches similarly construct participant-specific PET templates by coregistering and averaging serial PET images, then link these to participant-specific MRI templates (Lagarde et al., 2023; Schwarz et al., 2021). Serial PET measurements can then be obtained in a common anatomical space using a shared PET-template-to-MRI-template transformation, rather than estimating PET-to-MRI registration separately at each visit. Whether this approach improves regional FDG-PET quantification relative to independent, visit-specific processing in neurodegenerative disease remains unclear.

We addressed this question within two processing frameworks: FreeSurfer and an in-house framework built around the Mayo Clinic Adult Lifespan Template (MCALT), hereafter the MCALT Pipeline (Schwarz, Gunter, et al., 2017). Each framework was implemented in cross-sectional and longitudinal modes, yielding four processing streams: FreeSurfer Cross-sectional, FreeSurfer Longitudinal, MCALT Cross-sectional, and MCALT Longitudinal. Our primary comparisons assessed longitudinal versus cross-sectional processing within each framework. Secondary comparisons between frameworks assessed whether the complete implementations produced concordant measurements and trajectories. These comparisons also reflect differences in anatomical segmentation, atlas and reference-region definition, PET registration, and PET sharpening. The longitudinal implementations differed in an important respect: FreeSurfer Longitudinal used base-informed MRI reconstructions but registered each PET scan separately to its corresponding MRI, whereas MCALT Longitudinal used participant-specific PET and MRI templates linked by a shared PET-to-MRI transformation (see Methods).

Using the same examinations across all four streams, we addressed three questions. First, how well do the pipelines agree in regional standardized uptake value ratios (SUVRs) across visits from cognitively unimpaired (CU) participants and in participant-specific regional slopes? Second, does longitudinal processing reduce residual variability and estimated sample-size requirements relative to cross-sectional processing? Third, do the pipelines identify similar regional patterns of disease-related FDG decline across the AD and DLB spectra, and do they differ more in detecting weaker effects?

## METHODS

### Participants

Participants were drawn from the Mayo Clinic Alzheimer’s Disease Research Center and the Mayo Clinic Study of Aging (MCSA), a population-based epidemiologic study of aging in Olmsted County, Minnesota (Roberts et al., 2008). Participants with DLB met the 2017 consensus criteria for clinically probable DLB (McKeith et al., 2017). Participants with mild cognitive impairment with Lewy body features met the 2020 research criteria for prodromal DLB (McKeith et al., 2020). Participants with AD dementia met National Institute on Aging–Alzheimer’s Association criteria for dementia due to Alzheimer disease (McKhann et al., 2011). Diagnosis of mild cognitive impairment (MCI) was made according to the criteria by Petersen et al (Petersen, 2004; Petersen et al., 2013). Two CU cohorts were constructed from the MCSA: a CU-DLB cohort age- and sex-matched to the DLB-spectrum (DLB and MCI-LB) participants, and a CU-AD cohort age- and sex-matched to the AD-spectrum (AD and MCI-AD) participants. Analyses were restricted to examinations with complete measurements in all four pipelines, so that every pipeline was evaluated on identical participants and examinations.

### Neuroimaging acquisition

T1-weighted MRI and FDG-PET examinations were acquired according to standardized Mayo Clinic research imaging protocols described previously (Diaz-Galvan et al., 2023; Kantarci et al., 2021). MRI examinations were performed at 3 T on six scanners (three GE and three Siemens Prisma systems) using high-resolution three-dimensional magnetization-prepared T1-weighted imaging, with voxel dimensions of approximately 1.0 × 1.0 × 1.2 mm on GE systems and predominantly 0.8 or 1.0 mm isotropic on Siemens systems. During follow-up, 238 of 396 participants (60.1%) underwent MRI on more than one scanner. FDG-PET examinations were acquired in three-dimensional mode on five PET/CT scanner models: GE Discovery HR, RX, 690, and MI, and Siemens Biograph Vision 600. During follow-up, 216 participants (54.5%) underwent PET on more than one scanner model. FDG-PET acquisition began approximately 30 minutes after intravenous administration of [^18^F]FDG. Emission imaging typically comprised four frames, each lasting 120, 150, or 225 seconds, corresponding to acquisition windows of approximately 30–38, 30–40, or 30–45 minutes after injection, respectively. The frames were coregistered and summed, and CT was used for attenuation correction. MRI and PET examinations were acquired a median of 2 days apart.

### FDG-PET preprocessing pipelines

The same paired T1-weighted MRI and native FDG-PET examinations were processed using four pipelines: MCALT Longitudinal, MCALT Cross-sectional, FreeSurfer Longitudinal, and FreeSurfer Cross-sectional. Each pipeline generated regional FDG uptake measurements using its corresponding anatomical-processing and PET-to-MRI registration approach. A brief schematic of the four pipelines is provided in Figure 1.

**Figure 1.**
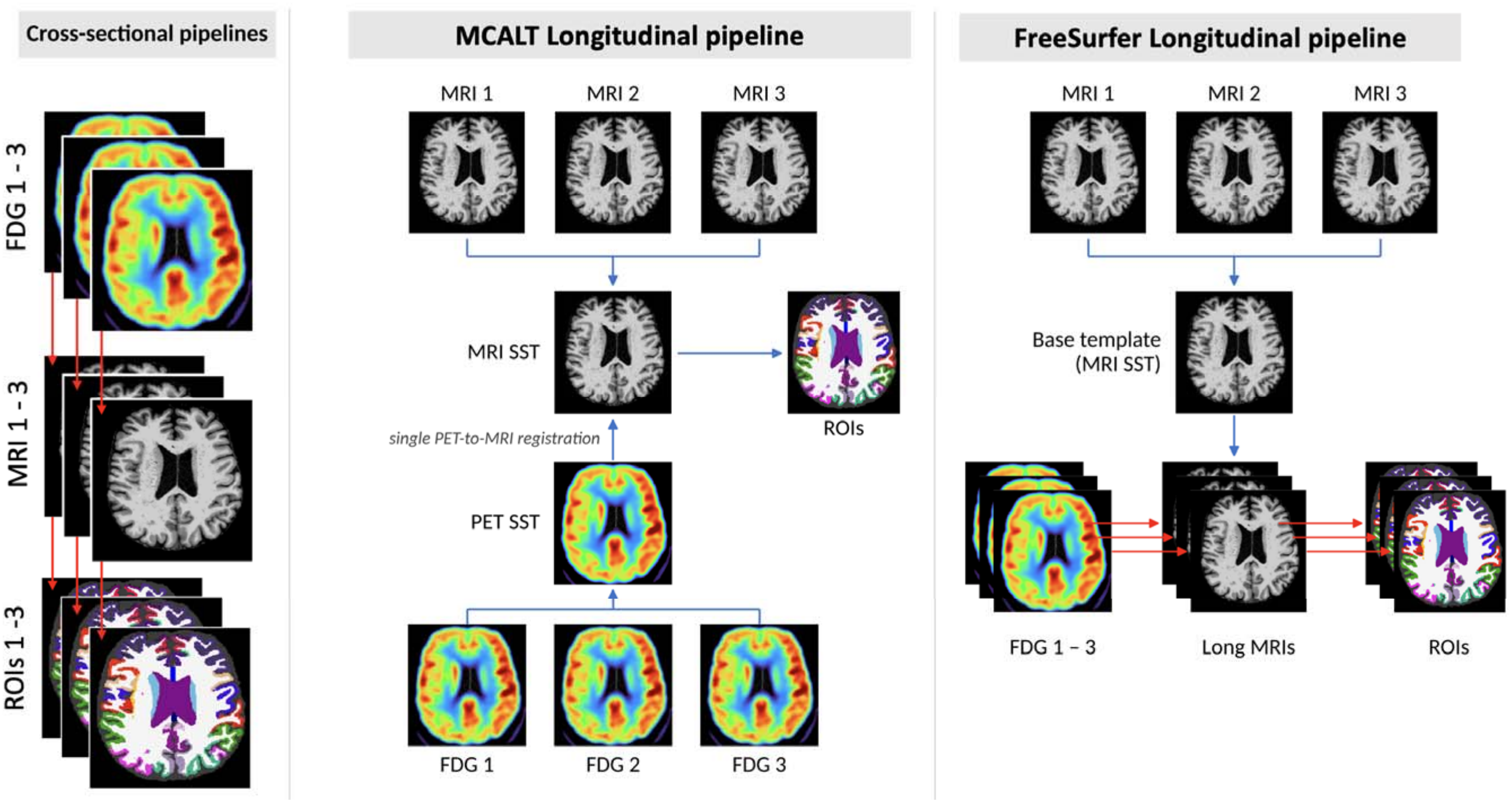
Schematic overview of the cross-sectional and longitudinal FDG-PET processing pipelines. Left: In the cross-sectional approaches, each paired FDG-PET and MRI examination was processed independently at each visit. Middle: In MCALT Longitudinal, serial MRI examinations were combined into a participant-specific MRI single-subject template (SST) and serial FDG-PET examinations into a PET SST, which was registered once to the MRI SST before regional quantification. Right: In FreeSurfer Longitudinal, serial MRI scans were used to construct an unbiased within-subject (base) template and base-informed longitudinal anatomical reconstructions, whereas FDG-PET images were registered independently to the corresponding longitudinal MRI at each visit. Both longitudinal pipelines use a participant-specific MRI template, but their implementations and PET registration strategies differ. Abbreviations: FDG-PET, [^18^F]fluorodeoxyglucose positron emission tomography; MCALT, Mayo Clinic Adult Lifespan Template; MRI, T1-weighted magnetic resonance imaging; ROI, region of interest; SST, single-subject template.

#### MCALT cross-sectional and longitudinal pipelines

FDG-PET measurements for the MCALT Pipeline were generated using an in-house image-processing framework based on Statistical Parametric Mapping version 12 (SPM12) Unified Segmentation, Advanced Normalization Tools (ANTs), and population-optimized templates, tissue priors, and atlas resources from MCALT, including the MCALT population template (Avants et al., 2010; Schwarz et al., 2021; Schwarz, Gunter, et al., 2017; Schwarz, Senjem, et al., 2017).

In the MCALT Cross-sectional stream, each FDG-PET image was rigidly registered to the corresponding visit-specific T1-weighted MRI. The T1-weighed MRI was segmented using SPM12 with MCALT priors and settings, and the MCALT atlases were warped and transformed to this space using ANTs. The PET image was resampled into the T1-weighted anatomical space containing the segmentations and atlases, and regional means were calculated in each atlas region. In the MCALT Longitudinal stream, all available T1-weighted MRI and FDG-PET examinations from a participant were processed in parallel. The serial T1-weighted images were first groupwise coregistered using affine registration. An in-house differential bias-correction procedure was then applied to harmonize MRI field-inhomogeneity artifacts across visits (Schwarz et al., 2021; Vemuri et al., 2015). The resulting corrected images were used to construct a nonlinear mean-space template using ANTs buildTemplateParallel (Avants et al., 2010). This mean image then underwent the cross-sectional SPM12 bias-correction procedure to produce the final participant-specific T1-weighted single-subject template (T1-SST). ANTs was used to estimate a single nonlinear registration between the MCALT population template and the T1-SST, which was used to propagate the MCALT atlas into the common T1-SST space. Each groupwise-coregistered, differential-bias-corrected T1-weighted image was subsequently resampled into T1-SST space and individually segmented to generate visit-specific tissue-class segmentations, which were used to remove majority-CSF voxels from the otherwise-consistent atlas regions. All serial FDG-PET examinations were used to construct a participant-specific mean-space PET single-subject template (PET-SST) using six-degree-of-freedom groupwise rigid registration. A single rigid registration was then estimated between the PET-SST and T1-SST. For each visit, the original FDG-PET image was resampled into the common T1-SST space using its visit-specific PET-to-PET-SST transformation together with the shared PET-SST-to-T1-SST transformation (Schwarz et al., 2021). Regional measurements were therefore obtained in a common participant-specific anatomical space using a shared atlas placement across time points (refined at each time point only by removing majority-CSF voxels from the template-space bias-corrected segmentations).

#### FreeSurfer cross-sectional and longitudinal pipelines

T1-weighted MRI scans were processed with FreeSurfer version 8.1.0 using its standard longitudinal workflow (https://surfer.nmr.mgh.harvard.edu/). This workflow generated an independent cross-sectional reconstruction for each MRI time point, an unbiased within-subject template from all available time points, and a corresponding longitudinal reconstruction of each time point using information from the within-subject template (Reuter & Fischl, 2011). The independent time point reconstructions constituted the FreeSurfer Cross-sectional stream, whereas the base-informed reconstructions constituted the FreeSurfer Longitudinal stream. For each participant, visit, and FreeSurfer stream, the native FDG-PET image was rigidly registered to the corresponding FreeSurfer conformed anatomical space using mri_coreg (six degrees of freedom, with the FreeSurfer brainmask as reference and 5-mm reference smoothing). The resulting transformation was applied with mri_vol2vol using trilinear interpolation, resampling the FDG-PET image into the corresponding FreeSurfer anatomical space so that the PET image and segmentation volume shared the same geometry.

#### Anatomical parcellation and regional FDG quantification

Mean regional FDG uptake was extracted using the Desikan–Killiany–Tourville atlas (Klein & Tourville, 2012). For the FreeSurfer streams, regional values were calculated using mri_segstats, with the registered PET image as the intensity image and the corresponding visit- and stream-specific aparc.DKTatlas+aseg.mgz segmentation as the label image. To provide corresponding anatomical labels for the MCALT streams, we constructed an in-house MCALT-space DKT atlas. Briefly, FreeSurfer was applied to the high-resolution MCALT T1 template, and the resulting aparc.DKTatlas+aseg and wmparc outputs were combined to create the MCALT-space DKT atlas. In the MCALT Cross-sectional stream, this atlas was propagated independently into each visit-specific anatomical space using the transformation estimated for that visit. In the MCALT Longitudinal stream, the atlas was propagated into the common participant-specific T1-SST space using the shared transformation between MCALT and the T1-SST, thereby maintaining consistent atlas placement across visits. For both MCALT streams, voxels segmented by SPM as majority-CSF were excluded from the ANTs-warped atlas regions, but the gray vs. white parcellations from the DKT atlas were used as-is and not further refined with the SPM segmentations. Our analyses included 74 ROIs: 62 cortical DKT regions, comprising 31 regions per hemisphere, and 12 subcortical regions comprising the bilateral amygdala, caudate, hippocampus, pallidum, putamen, and thalamus. Figure 2 illustrates the anatomical labels included in the analyses.

**Figure 2.**
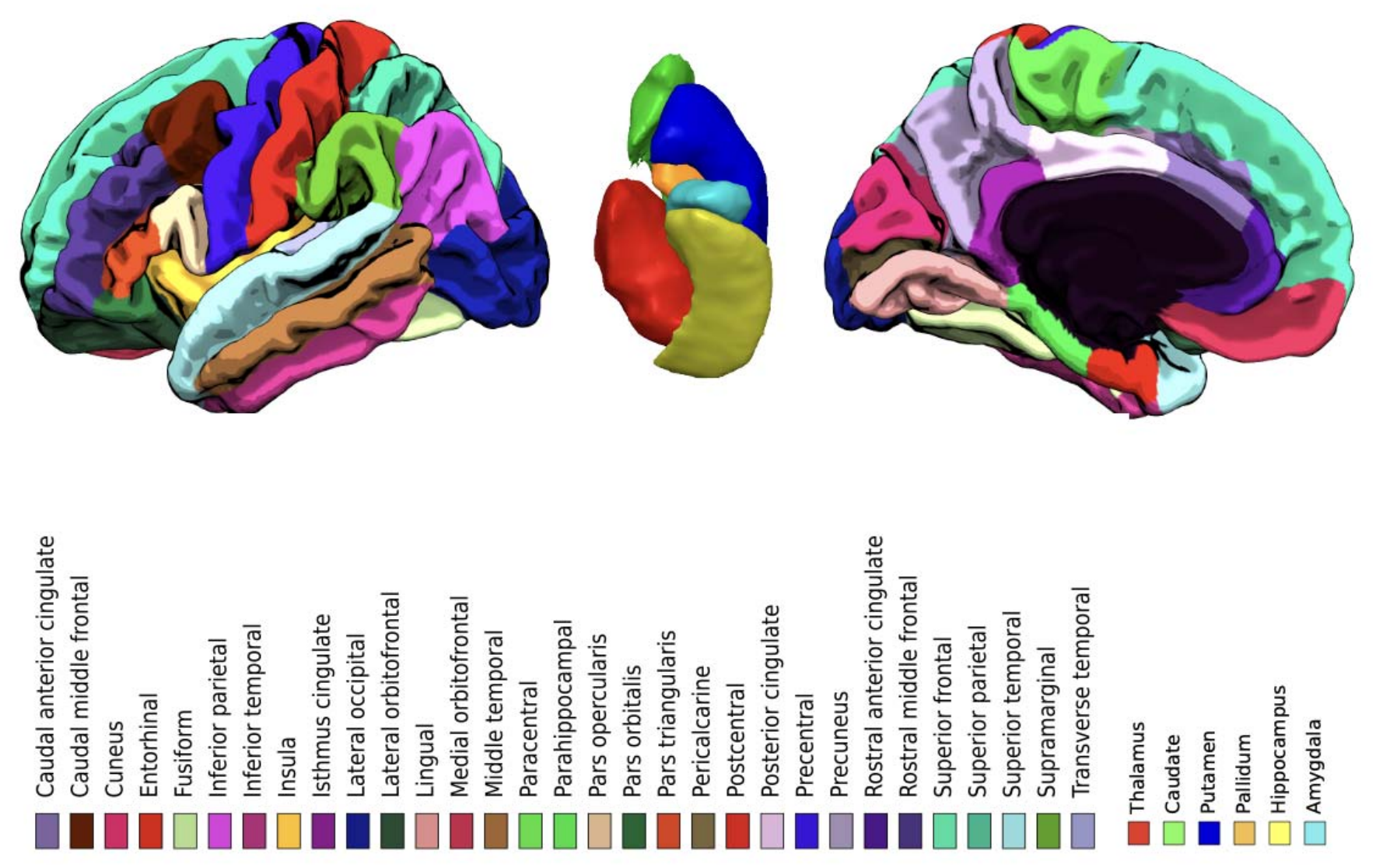
Anatomical regions included in the regional FDG-PET analyses. Surface renderings illustrate the DKT cortical parcellation together with the six bilateral subcortical structures included in the analysis. The final set comprised 74 regions of interest: 62 cortical DKT regions (31 per hemisphere) and 12 subcortical regions comprising the bilateral thalamus, caudate, putamen, pallidum, hippocampus, and amygdala. Colors correspond to the regional labels shown below the renderings. Abbreviations: DKT, Desikan–Killiany–Tourville; FDG-PET, [^18^F]fluorodeoxyglucose positron emission tomography; ROI, region of interest.

#### Pons reference region and SUVR calculation

For the FreeSurfer streams, the pons reference region was derived using FreeSurfer’s brainstem substructures segmentation module, which segments the brainstem into medulla, pons, midbrain, and superior cerebellar peduncle using a probabilistic atlas and Bayesian inference applied to the T1-weighted MRI separately to each visit- and stream-specific anatomical output (Iglesias et al., 2015). For the MCALT streams, the pons reference region was defined in MCALT template space and propagated using the same registration framework as the anatomical atlas. In the MCALT Cross-sectional stream, the pons region was propagated independently into each visit-specific anatomical space. In the MCALT Longitudinal stream, it was propagated into the common T1-SST space using the shared transformation between MCALT and the T1-SST. For each pipeline and visit, mean FDG uptake in each ROI was divided by the corresponding mean pons FDG uptake to calculate standardized uptake value ratios (SUVRs).

### Statistical analyses

All statistical analyses were performed in R version 4.5.1.

#### Sample characteristics

Baseline demographic and clinical characteristics were summarized using each participant’s first imaging visit. Continuous variables were summarized as mean (SD) and compared across groups using the Kruskal-Wallis rank sum test. Categorical variables were summarized as n (%) and compared using Fisher’s exact test.

#### Regional SUVR agreement across pipelines

Agreement between processing pipelines was evaluated in CU participants pooled across the CU-AD and CU-DLB comparison cohorts, using all 520 visits from 199 participants. Agreement was quantified using the Pearson correlation, mean bias, SD of the paired differences, 95% limits of agreement, root mean square error (RMSE), and mean absolute error (MAE). Bias was defined as Pipeline Y minus Pipeline X, and the 95% limits of agreement were calculated as the mean bias ± 1.96 times the SD of the paired differences. Agreement was then visualized using scatterplots and Bland–Altman plots.

#### Participant-specific regional slope agreement

Participant-specific slope agreement was evaluated in the pooled CU participants. For each processing pipeline and each of the 74 ROIs, a linear mixed-effects (LME) model was fitted with time from baseline as a fixed effect and participant-specific correlated random intercepts and slopes:

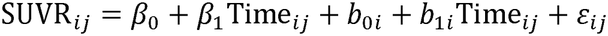

Models were estimated using restricted maximum likelihood (REML). For each participant, we calculated their conditional slope as the fixed time coefficient plus their empirical-Bayes random-slope estimate. For each ROI, slopes were compared across the six pipeline pairs using Pearson correlation, mean bias, SD of the paired differences, 95% Bland–Altman limits of agreement, RMSE, and MAE. Agreement statistics were calculated separately for each ROI and summarized across the 74 ROIs using medians and interquartile ranges.

#### Longitudinal variance components and relative sample-size requirements

Longitudinal measurement variability was evaluated in pooled CU participants. For each pipeline and ROI, an LME model included baseline age, sex, and time from baseline as fixed effects and participant-specific correlated random intercepts and slopes. Models were estimated using REML. We extracted the random-intercept SD (τ□), random-slope SD (ω), residual SD (σ), and the ratio τ /σ. These measures were summarized across the 74 ROIs using medians and interquartile ranges (Tustison et al., 2019). Residual variability was additionally compared between pipelines using paired within-ROI residual-variance ratios. Relative sample-size requirements were estimated from the random-slope and residual variance components based on the longitudinal mixed-effects formulation of Ard and Edland (2011) (Ard & Edland, 2011). For pipeline (p) and region (k), the variance term determining sample size was:

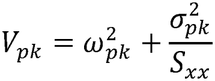

where ω represents between-participant variability in rates of change, σ represents residual visit-to-visit variability, and S_xx_ reflects the number and spacing of visits. Relative sample-size requirements were calculated by dividing the variance term for each pipeline by that of MCALT Longitudinal (reference) within the same ROI. Values greater than 1 indicated proportionally larger sample-size requirements. The primary design assumed visits at baseline, 12 months, and 24 months (S_xx_ = 2). Estimates were interpreted as relative model-based requirements rather than absolute trial sample sizes. Next, we estimated sampling uncertainty using 1,000 participant-level bootstrap replicates (Cash et al., 2015; Schwarz, Senjem, et al., 2017).

#### Group differences in FDG decline

Primary analyses compared the AD spectrum (MCI-AD and AD) with CU-AD and the DLB spectrum (MCI-LB and DLB) with CU-DLB; secondary analyses examined MCI-AD versus CU-AD and MCI-LB versus CU-DLB. Separate linear mixed-effects models were fitted for each pipeline and ROI, with baseline age, sex, time from baseline, diagnostic group, and group-by-time interaction as fixed effects and participant-specific correlated random intercepts and slopes:

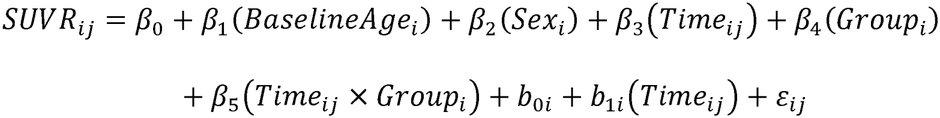

Our primary parameter of interest here was the group-by-time interaction coefficient (β□), representing the difference in annual SUVR change between each disease group and its corresponding CU group; negative coefficients indicated more-negative disease slopes, whereas positive coefficients indicated less-negative or more-positive disease slopes. Two-sided t-tests with Satterthwaite-approximated degrees of freedom, implemented in lmerTest, were used to evaluate this interaction. P values were adjusted across the 74 ROIs within each pipeline and diagnostic contrast using the Benjamini-Hochberg false discovery rate (FDR) procedure, with FDR q < 0.05 considered statistically significant. Cross-pipeline consistency was assessed using Pearson and Spearman correlations of ROI-level interaction estimates and t-statistics, and Jaccard overlap of FDR-significant ROI sets.

## RESULTS

### Sample characteristics

Baseline demographic and characteristics are summarized in Table 1. The cohort included 396 participants: 99 CU-DLB, 48 MCI-LB, 49 DLB, 100 CU-AD, 50 MCI-AD, and 50 AD participants, contributing a total of 1,090 imaging visits. The two CU cohorts contributed 520 visits. Within the DLB spectrum, groups did not differ significantly in age, sex, education, or APOE ε4 positivity. Within the AD spectrum, groups did not differ significantly in age or sex, but differed significantly in terms of education years (p = 0.041) and APOE ε4 positivity (p < 0.001). CDR sum of boxes and MMSE scores differed across diagnostic groups (p < 0.001), with greater clinical impairment in the MCI and dementia groups.

**Table 1.** Baseline sample characteristics by disease spectrum.

|  | **DLB spectrum** |  |  |  | **AD spectrum** |  |  |  |
| **Characteristic** | **CU-DLB**<br>N = 99 | **MCI-LB**<br>N = 48 | **DLB**<br>N = 49 | **p-value** | **CU-AD**<br>N = 100 | **MCI-AD**<br>N = 50 | **AD**<br>N = 50 | **p-value** |
|---|---|---|---|---|---|---|---|---|
| **Sex** |  |  |  | 0.463 |  |  |  | >0.999 |
| Female | 12 (12%) | 3 (6.3%) | 7 (14%) |  | 50 (50%) | 25 (50%) | 25 (50%) |  |
| Male | 87 (88%) | 45 (94%) | 42 (86%) |  | 50 (50%) | 25 (50%) | 25 (50%) |  |
| **Age (years)** | 68.6 (9.3) | 69.0 (7.5) | 70.1 (8.2) | 0.455 | 67.8 (8.8) | 69.7 (7.9) | 66.9 (9.6) | 0.213 |
| **Education (years)** | 16.0 (2.7) | 16.5 (2.9) | 15.5 (3.2) | 0.224 | 15.3 (2.4) | 16.3 (2.7) | 15.2 (2.3) | 0.041 |
| **APOE ε4 positive** | 33 (33%) | 16 (36%) | 20 (42%) | 0.637 | 23 (23%) | 34 (72%) | 35 (73%) | <0.001 |
| **CDR sum of boxes** | 0.0 (0.1) | 1.6 (0.8) | 4.3 (1.8) | <0.001 | 0.0 (0.0) | 1.3 (1.0) | 4.6 (3.1) | <0.001 |
| **MMSE** | 28.8 (1.1) | 27.4 (1.9) | 23.8 (4.2) | <0.001 | 28.9 (1.0) | 26.6 (2.7) | 21.1 (5.5) | <0.001 |

Value presented as n (%) for categorical variables and mean (SD) for continuous variables. P values represent omnibus comparisons across the three diagnostic groups within each disease spectrum and were calculated using Fisher’s exact test for categorical variables and the Kruskal-Wallis rank-sum test for continuous variables. Abbreviations: AD, Alzheimer disease; APOE, apolipoprotein E; CDR, Clinical Dementia Rating; CU-AD, cognitively unimpaired comparison cohort for the AD spectrum; CU-DLB, cognitively unimpaired comparison cohort for the DLB spectrum; DLB, dementia with Lewy bodies; MCI-AD, mild cognitive impairment in the AD spectrum; MCI-LB, mild cognitive impairment with Lewy bodies; MMSE, Mini-Mental State Examination; SD, standard deviation.

### Agreement across processing pipelines

Across all CU visits, regional SUVR measurements were highly correlated across all six pipeline pairs (pooled r = 0.975–0.999; Figure 3). Agreement was closest between FreeSurfer Longitudinal and FreeSurfer Cross-sectional and remained high between MCALT Longitudinal and MCALT Cross-sectional. Mean biases were small overall and exact bias, RMSE, and 95% Bland–Altman limits of agreement are shown in Figure 3. Median ROI-level correlations of participant-specific regional slopes were also high across all six pipeline pairs (r = 0.915–0.989), although agreement was lower in some individual ROIs. Slope agreement followed the same pattern, again strongest for FreeSurfer Longitudinal versus FreeSurfer Cross-sectional (median r = 0.989, IQR 0.983–0.994), with a median 95% limits-of-agreement span of 0.00210 SUVR/year. MCALT Longitudinal versus MCALT Cross-sectional slopes were also strongly correlated (median r = 0.937, IQR 0.877–0.964) but showed greater dispersion, with a median limits-of-agreement span of 0.00465 SUVR/year, approximately 2.2x wider than for FreeSurfer.

**Figure 3.**
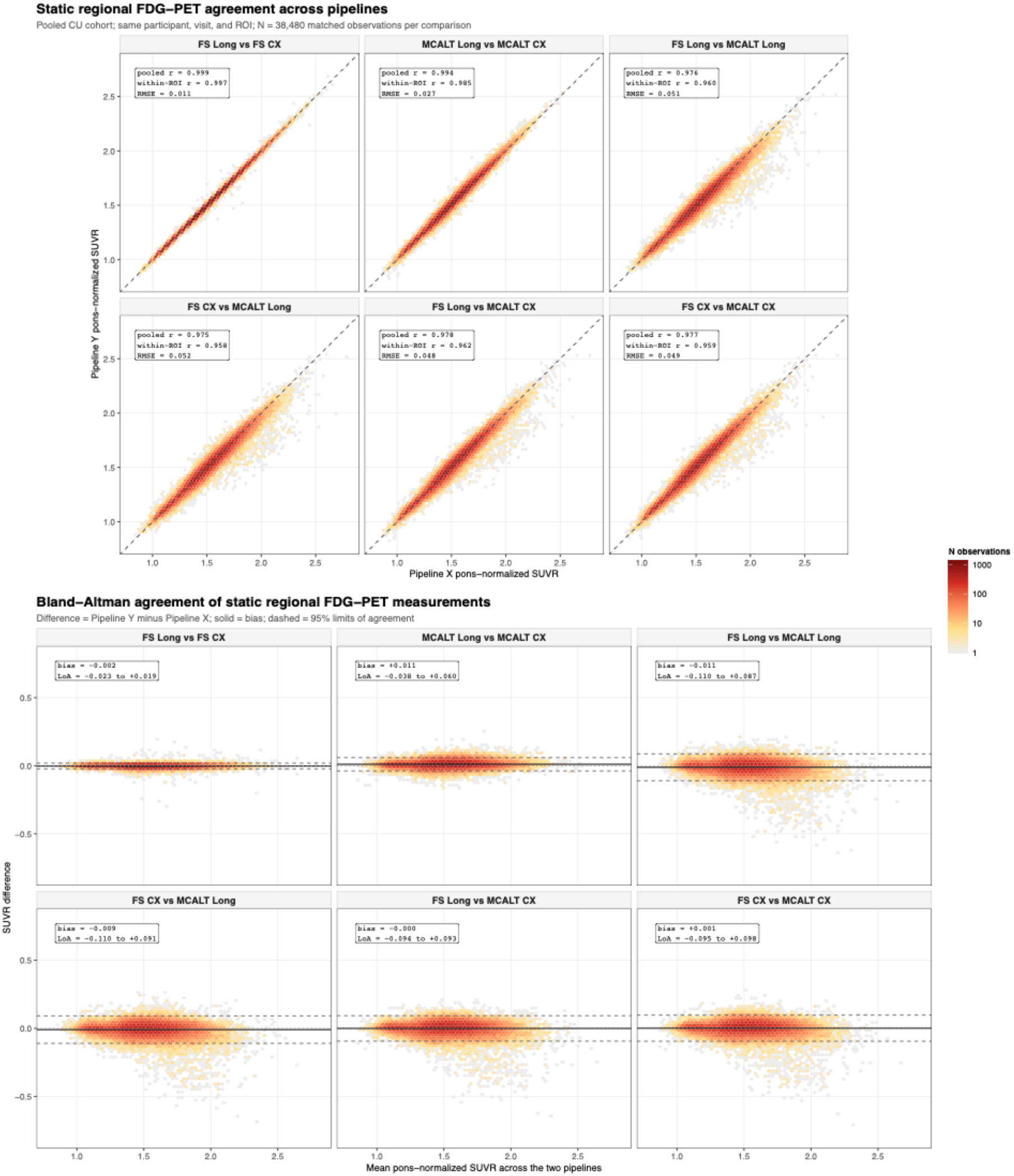
Agreement of regional FDG-PET measurements across processing pipelines in CU participants. CU-AD and CU-DLB participants were pooled for the agreement analysis. The top row shows hexbin scatter plots of regional FDG SUVRs for each of the six pairwise pipeline comparisons; the dashed diagonal line indicates perfect agreement. The bottom row shows the corresponding Bland–Altman plots. Abbreviations: CU, cognitively unimpaired; CX, cross-sectional; FDG-PET, fluorodeoxyglucose positron emission tomography; FS, FreeSurfer; Long, longitudinal; MCALT, Mayo Clinic Adult Lifespan Template; ROI, region of interest; SUVR, standardized uptake value ratio.

### Longitudinal variance components

MCALT Longitudinal showed the lowest unexplained within-participant variability, with a median residual SD of 0.041 SUVR (IQR, 0.036–0.050), compared with 0.044 (0.036–0.051) for FreeSurfer Longitudinal, 0.045 (0.037–0.052) for FreeSurfer Cross-sectional, and 0.045 (0.040–0.054) for MCALT Cross-sectional (Figure 4A). MCALT Longitudinal had lower residual SD than MCALT Cross-sectional in all 74 ROIs, FreeSurfer Cross-sectional in 70, and FreeSurfer Longitudinal in 68, and had the lowest residual SD overall in 67 of 74 ROIs. Based on median within-ROI variance ratios, MCALT Longitudinal had 9.0%, 9.2%, and 16.1% lower residual variance than FreeSurfer Longitudinal, FreeSurfer Cross-sectional, and MCALT Cross-sectional, respectively.

**Figure 4.**
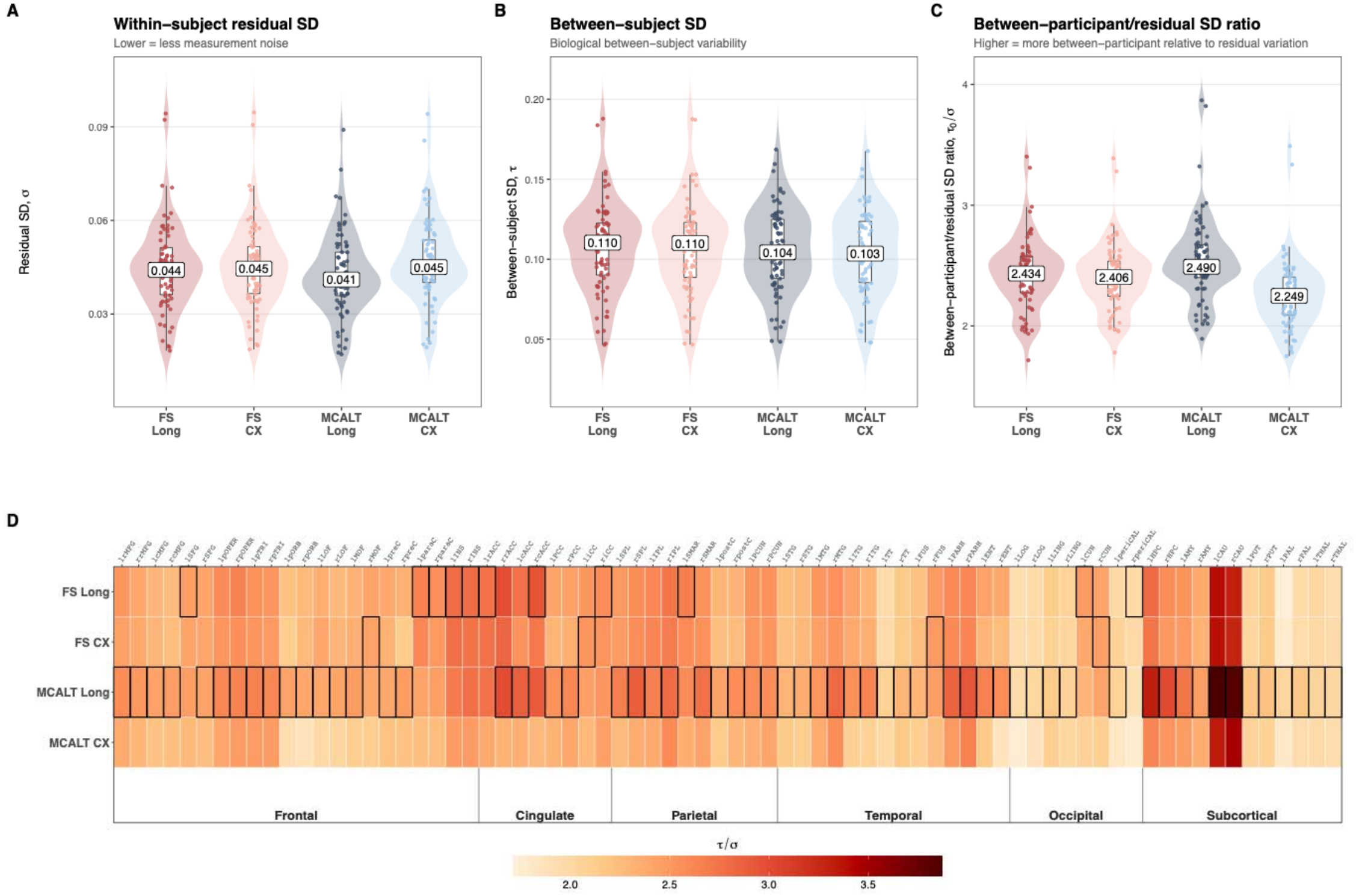
Longitudinal variance components across FDG-PET processing pipelines in cognitively unimpaired participants. A–C, Across-ROI distributions of residual SD (σ; A), random-intercept SD (τ□; B), and the between-participant-to-residual SD ratio (τ□/σ; C) across 74 ROIs. D, ROI-specific τ□/σ values grouped by anatomical lobe and pipeline; black borders identify the pipeline with the highest value within each ROI. Abbreviations: CU, cognitively unimpaired; CX, cross-sectional; FDG-PET, fluorodeoxyglucose positron emission tomography; FS, FreeSurfer; Long, longitudinal; MCALT, Mayo Clinic Adult Lifespan Template; ROI, region of interest; SD, standard deviation.

Between-participant variability was broadly similar across pipelines. Median random-intercept SDs were 0.110 for both FreeSurfer pipelines, 0.104 for MCALT Longitudinal, and 0.103 for MCALT Cross-sectional (Figure 4B). Median random-slope SD was lowest for MCALT Longitudinal (0.0057 SUVR/year), compared with 0.0063 for FreeSurfer Longitudinal, 0.0061 for FreeSurfer Cross-sectional, and 0.0066 for MCALT Cross-sectional. MCALT Longitudinal also had the highest median τ /σ ratio (2.490; IQR, 2.400–2.672), compared with 2.434 (2.275–2.577) for FreeSurfer Longitudinal, 2.406 (2.246–2.536) for FreeSurfer Cross-sectional, and 2.249 (2.092–2.405) for MCALT Cross-sectional (Figure 4C). MCALT Longitudinal also had the highest τ /σ ratio in 59 of 74 ROIs and a higher ratio than MCALT Cross-sectional in every ROI (Figure 4D).

### Relative sample-size requirements

Based on the variance components from the pooled CU participants and assuming the same underlying effect across pipelines, MCALT Longitudinal yielded the lowest estimated sample-size requirements (Table 2). For a three-visit, 24-month design, the median relative requirement across 74 ROIs was 1.092 for FreeSurfer Longitudinal (IQR, 1.045–1.191), 1.097 for FreeSurfer Cross-sectional (1.056–1.222), and 1.193 for MCALT Cross-sectional (1.118–1.282), with MCALT Longitudinal as the reference (1.000). In other words, the other pipelines were estimated to require 9.2%, 9.7%, and 19.3% more participants, respectively.

**Table 2.** Estimated relative sample-size requirements across FDG-PET processing pipelines.

| **Pipeline** | **Relative sample-size requirement, median (IQR)** | **Relative increase vs MCALT Longitudinal** | **95% bootstrap CI for relative increase** |
|---|---|---|---|
| MCALT Longitudinal | 1.000 (reference) | — | — |
| FreeSurfer Longitudinal | 1.092 (1.045–1.191) | 9.2% | 5.9%–14.9% |
| FreeSurfer Cross-sectional | 1.097 (1.056–1.222) | 9.7% | 6.5%–15.4% |
| MCALT Cross-sectional | 1.193 (1.118–1.282) | 19.3% | 15.0%–23.1% |

Relative sample-size requirements were estimated for a balanced three-visit clinical trial design over 24 months and are presented as the median (IQR) across 74 ROIs. MCALT Longitudinal was the reference pipeline (1.000) such that values 1 indicate proportionally larger sample-size requirements. Percentile 95% CIs were obtained from 1,000 participant-level bootstrap replicates. IQRs reflect variation across ROIs, whereas bootstrap CIs reflect sampling uncertainty. Abbreviations: CI, confidence interval; FDG-PET, fluorodeoxyglucose positron emission tomography; IQR, interquartile range; MCALT, Mayo Clinic Adult Lifespan Template; ROI, region of interest.

### Group differences in FDG decline

#### AD spectrum vs. CU

The AD spectrum analysis included 200 participants and 531 imaging visits (100 CU-AD, 50 MCI-AD, and 50 AD). Group-by-time interactions were FDR-significant in 67 of 74 ROIs with FreeSurfer Longitudinal, 66 with FreeSurfer Cross-sectional, and 68 with each MCALT pipeline; 66 ROIs were significant across all four pipelines (Figure 5A). Regional effects were highly concordant, with pairwise correlations of interaction estimates ranging from r = 0.924–0.997 and Spearman rho = 0.942–0.994. Corresponding t-statistics were similarly concordant (r = 0.918–0.997; Spearman rho = 0.953–0.996; Figure 6A), and overlap of FDR-significant ROI sets was high (mean Jaccard index = 0.968; range, 0.943–0.985).

**Figure 5.**
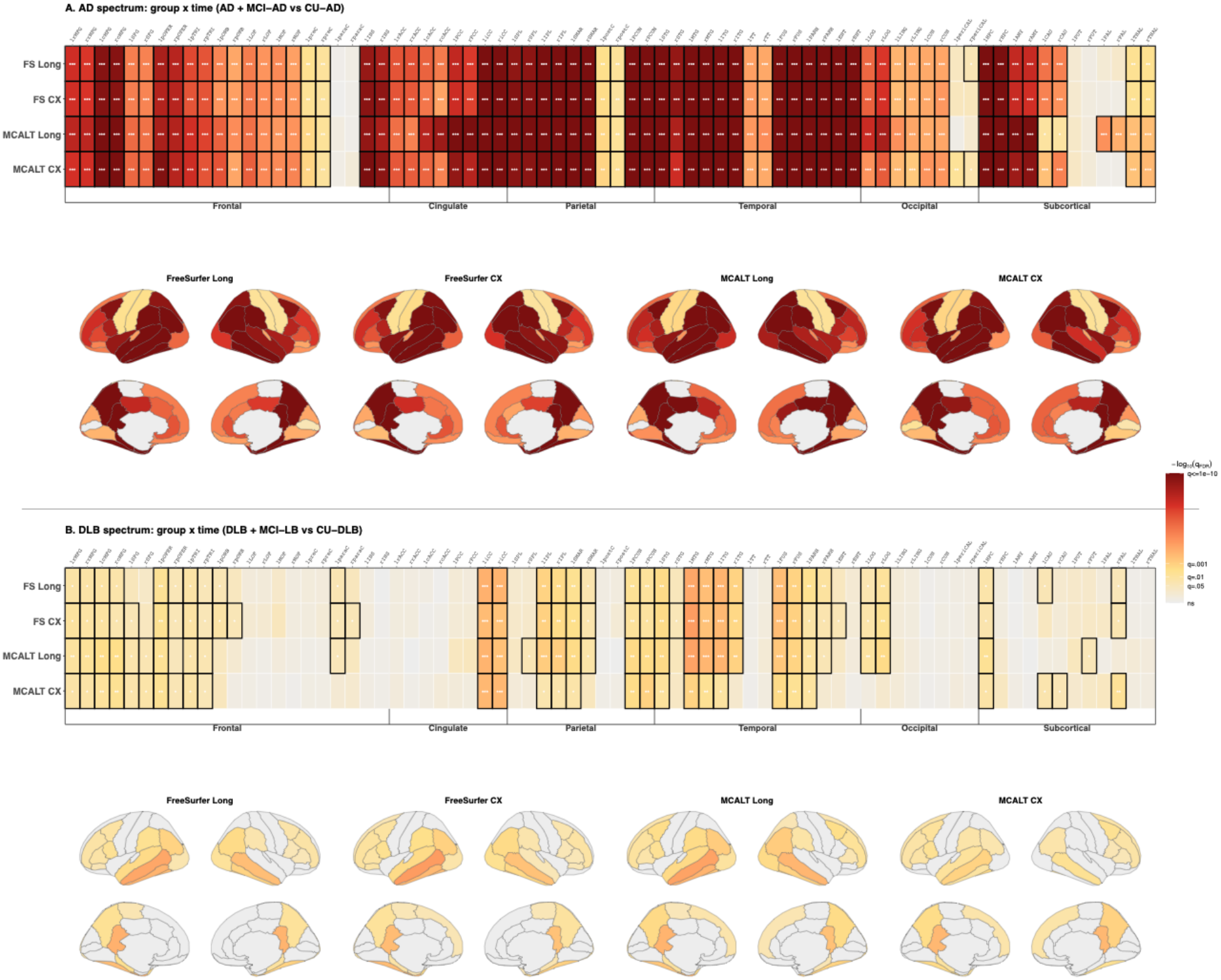
Cross-pipeline patterns of longitudinal FDG-PET group differences in the AD and DLB spectra. A, AD-spectrum comparison of MCI-AD and AD versus CU-AD. B, DLB-spectrum comparison of MCI-LB and DLB versus CU-DLB. Heatmaps show FDR-adjusted significance of group-by-time interactions across 74 ROIs for the four processing pipelines, grouped by anatomical lobe. Color intensity represents −log□□(q); black borders denote FDR q < 0.05, with *q < 0.05, **q < 0.01, and ***q < 0.001. Cortical maps show FDR-significant regions in lateral and medial view while the nonsignificant regions are colored gray. Color reflects statistical significance, not effect magnitude or direction. P values were FDR-adjusted across 74 ROIs separately within each pipeline and diagnostic contrast. Abbreviations: AD, Alzheimer disease; CU, cognitively unimpaired; CX, cross-sectional; DLB, dementia with Lewy bodies; FDR, false discovery rate; FS, FreeSurfer; Long, longitudinal; MCI-AD, mild cognitive impairment in the AD spectrum; MCI-LB, mild cognitive impairment with Lewy bodies; MCALT, Mayo Clinic Adult Lifespan Template; ROI, region of interest.

**Figure 6.**
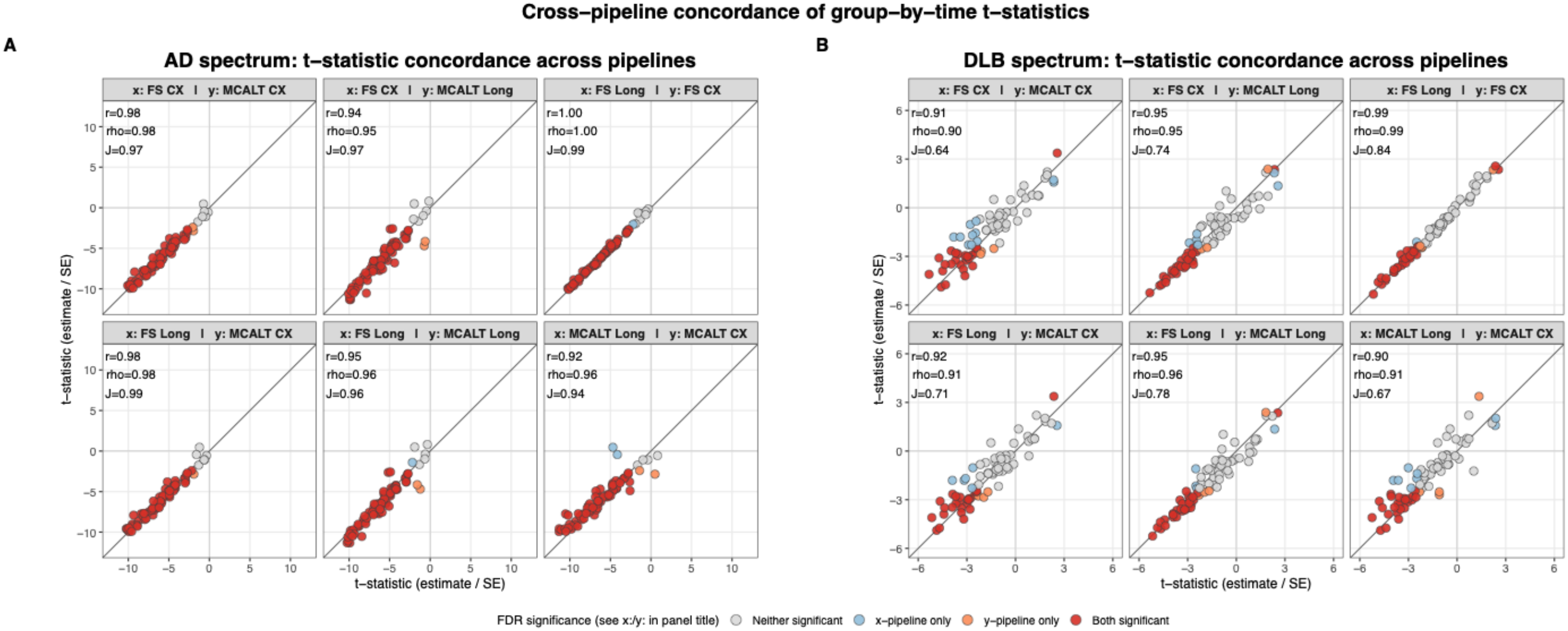
Cross-pipeline concordance of longitudinal FDG-PET group-by-time t-statistics. A, AD-spectrum comparison of MCI-AD and AD versus CU-AD. B, DLB-spectrum comparison of MCI-LB and DLB versus CU-DLB. Each point represents one of 74 ROIs and plots the group-by-time interaction t-statistic from one processing pipeline against that from another. Points are classified by FDR significance (q < 0.05): gray, neither pipeline was significant; blue, x-axis pipeline only; orange, y-axis pipeline only; red, both pipelines significant. Within each panel, r and ρ denote Pearson and Spearman rho correlations between ROI-level t-statistics, and J denotes the Jaccard index for overlap of FDR-significant ROI sets. Abbreviations: AD, Alzheimer disease; CU, cognitively unimpaired; CX, cross-sectional; DLB, dementia with Lewy bodies; FDR, false discovery rate; FS, FreeSurfer; Long, longitudinal; MCALT, Mayo Clinic Adult Lifespan Template; MCI-AD, mild cognitive impairment in the AD spectrum; MCI-LB, mild cognitive impairment with Lewy bodies; ROI, region of interest; SE, standard error.

#### DLB spectrum vs. CU

The DLB-spectrum analysis included 196 participants and 559 imaging visits (99 CU-DLB, 48 MCI-LB, and 49 DLB). Group-by-time interactions were FDR-significant in 32 ROIs with FreeSurfer Longitudinal, 36 with FreeSurfer Cross-sectional, 32 with MCALT Longitudinal, and 28 with MCALT Cross-sectional. Of these, 30, 33, 30, and 27 ROIs, respectively, had negative interactions indicating more-negative disease slopes; the remaining significant interactions were positive. Twenty-two ROIs had significant negative interactions in all four pipelines (Figure 5B). Regional effects remained strongly concordant (r = 0.916–0.995; Spearman rho = 0.928–0.989) and the corresponding t-statistics were also highly correlated (r = 0.898–0.993; Spearman rho = 0.896–0.990; Figure 6B). Overlap of FDR-significant ROI sets was lower than in the AD spectrum but remained substantial (mean Jaccard index = 0.730; range, 0.641–0.838). We note that bilateral lateral occipital effects were statistically significant with both FreeSurfer pipelines and MCALT Longitudinal but not for MCALT Cross-sectional.

#### MCI-AD vs. CU

The secondary MCI-AD analysis included 50 MCI-AD and 100 CU-AD participants across 396 imaging visits. Group-by-time interactions were FDR-significant in 20 ROIs with each FreeSurfer pipeline, 22 with MCALT Longitudinal, and 23 with MCALT Cross-sectional. 20 ROIs were FDR-significant across all four pipelines. All significant effects indicated faster decline in MCI-AD, with median MCI-AD slopes across significant ROIs ranging from −0.0200 to −0.0169 SUVR/year. Cross-pipeline concordance was also high for group x time interaction estimates (r = 0.939–0.993; Spearman rho = 0.927–0.992) and t-statistics (r = 0.949–0.993; Spearman rho = 0.948–0.987; Supplementary Figure S1A). Overlap of FDR-significant ROI sets was also substantial (mean Jaccard index = 0.893; range, 0.800–1.000).

#### MCI-LB vs. CU

The secondary MCI-LB analysis included 48 MCI-LB and 99 CU-DLB participants across 415 imaging visits. Fewer regions showed significant differences than in the other comparisons: group-by-time interactions were FDR-significant in 2 ROIs with FreeSurfer Longitudinal, 2 with FreeSurfer Cross-sectional, 3 with MCALT Longitudinal, and none with MCALT Cross-sectional. Overlap of FDR-significant ROI sets was low (mean Jaccard index = 0.389; range, 0.000–1.000). Nevertheless, ROI-level interaction estimates remained strongly correlated across pipelines (Pearson r = 0.927–0.995; Spearman rho = 0.924–0.988), as did the corresponding t-statistics (Pearson r = 0.927–0.994; Spearman rho = 0.928–0.992).

## DISCUSSION

### Summary

In this study, we compared cross-sectional and longitudinal implementations of FreeSurfer and the MCALT pipeline to determine whether longitudinal image processing improves detection of regional metabolic decline on FDG-PET. There are 3 main findings. First, regional SUVRs across CU visits were highly concordant across all four pipelines, and participant-specific regional slopes also showed strong agreement. Second, MCALT Longitudinal had the lowest residual variability, including 16.1% lower residual variance than MCALT Cross-sectional. The other pipelines were estimated to require 9.2%–19.3% more participants under a three-visit, 24-month design. FreeSurfer Longitudinal and Cross-sectional had similar residual variability. Third, all four pipelines identified similar regional patterns of disease-related change, particularly in the AD spectrum. Differences in which regions reached statistical significance were greater in the DLB spectrum and MCI-LB. Thus, pipeline choice affected measurement variability and the detection of weaker effects more than the overall pattern of disease-related change

### Agreement in regional SUVRs and slopes

Regional SUVRs were highly correlated across all six pipeline pairs as were participant-specific regional slopes over time. The pipelines therefore produced similar relative rankings of participants’ rates of change. Slope agreement was closest between FreeSurfer Longitudinal and FreeSurfer Cross-sectional. MCALT Longitudinal and MCALT Cross-sectional slopes were also strongly correlated but their limits-of-agreement span was approximately 2.2-fold wider (0.00465 SUVR/year. The larger differences between both MCALT streams may reflect their different approaches to processing both PET and MRI. However, correlation and agreement alone do not establish which pipeline is more precise or accurate. We therefore examined whether leveraging shared information across serial examinations reduced unexplained within-participant variability and improved the statistical efficiency of longitudinal FDG-PET measurement in CU.

### Longitudinal measurement variability and sample-size requirements

Variance components and sample-size requirements were evaluated in CU participants to assess measurement precision in a population with less disease-related longitudinal signal and heterogeneity. MCALT Longitudinal showed the most favorable variance profile across the 74 DKT regions, with the lowest residual variability and highest between-participant-to-residual SD ratio (τ /σ). Its median residual SD (0.041 SUVR) was lower than FreeSurfer Longitudinal (0.044), FreeSurfer Cross-sectional (0.045), and MCALT Cross-sectional (0.045), and it yielded the highest τ /σ ratio in 59 of 74 regions. As demonstrated in longitudinal structural MRI benchmarking, reducing residual variability while preserving between-participant variability is a desirable measurement property because it can improve the separation of systematic between-participant differences from unexplained within-participant variation (Tustison et al., 2019). Our τ /σ results mirror this pattern for FDG-PET, with MCALT Longitudinal having the highest median ratio among the four pipelines and MCALT Cross-sectional showing the least favorable ratio. MCALT Longitudinal was designed directly to reduce impacts of imprecision in the PET-MRI registration step on longitudinal quantification, resulting from our group’s earlier exploration of its effects (Schwarz, Jones, et al., 2017)

The variance advantage of MCALT Longitudinal translated into lower estimated sample-size requirements. For a three-visit, 24-month design, FreeSurfer Longitudinal was estimated to require 9.2% more participants (95% bootstrap CI, 5.9%–14.9%), FreeSurfer Cross-sectional 9.7% more (6.5%–15.4%), and MCALT Cross-sectional 19.3% more (15.0%–23.1%). These comparisons assumed the same underlying effect and study design across pipelines. They suggest that lower measurement variability could help studies of subtle FDG change. However, the estimates were based on CU participants and do not establish the sample sizes needed in symptomatic groups or treatment trials.

A notable finding from our analysis was the similarity between FreeSurfer Longitudinal and FreeSurfer Cross-sectional across regional SUVR agreement, slope concordance, and variance decomposition. The median residual-variance ratio for FreeSurfer Longitudinal relative to Cross-sectional was 0.988, corresponding to a very slight 1.2% reduction (95% bootstrap CI, −0.5% to 2.8%), while pooled regional SUVR agreement across CU visits between the two streams was r = 0.999, the highest of any pipeline pair. This contrasts with the precision gains consistently reported for longitudinal FreeSurfer processing of structural MRI morphometry (Hedges et al., 2022; Tustison et al., 2019). For morphometric endpoints, the anatomical reconstruction itself constitutes the measurement, so stabilizing it across visits directly stabilizes the outcome. For FDG-PET, however, anatomical reconstruction is only one component of a longer processing chain, while PET-to-MRI registration, regional sampling, interpolation, and reference-region estimation remain visit-specific in both FreeSurfer streams. The minimal difference between the two streams therefore suggests that longitudinal stabilization of anatomy alone provides little additional benefit for regional FDG-PET precision, while other components of the PET quantification chain may contribute to visit-to-visit variability. A practical corollary for researchers already using FreeSurfer for structural MRI, a common scenario given its widespread adoption, is that adopting the longitudinal stream for FDG-PET quantification may offer little additional precision benefit. Cross-sectional MRI processing may therefore be an acceptable, lower-complexity alternative when regional FDG-PET quantification is the primary endpoint.

### Consistency of disease-related trajectories of FDG-PET decline

Despite the precision differences described above, all four pipelines showed strongly concordant patterns of disease-related FDG decline across the AD spectrum. Group-by-time interactions were FDR-significant in 66–68 of 74 regions depending on pipeline, with 66 regions significant across all four and pairwise Jaccard indices ranging from 0.943–0.985. These findings are consistent with the expectation that strong, spatially extensive biological effects are relatively robust to processing choices.

However, we observed pipeline differences emerging in the contrast between DLB spectrum and CU. Here, the number of regions with FDR-significant group-by-time interactions ranged from 28 to 36 across pipelines, with a mean Jaccard index of 0.730 compared with 0.968 in the AD spectrum. Divergence was greatest in the MCI-LB contrast, where significant regions ranged from 0 with MCALT Cross-sectional to just 3 with MCALT Longitudinal, with no region significant across all four pipelines (mean Jaccard index = 0.389). Importantly, continuous effects remained strongly concordant even when detection yield differed: pairwise correlations of ROI-level t-statistics in MCI-LB ranged from r = 0.927 to 0.994. Thus, the pipelines broadly agreed on the regional pattern of effects, while modest differences in measurement precision could influence whether weaker effects crossed the FDR significance threshold. This is particularly relevant to prodromal DLB, for which FDG-PET has been proposed as a progression outcome measure (Lichter & Hershey, 2023) but longitudinal evidence remains limited (Kantarci et al., 2021; van Alphen et al., 2026).

### Caveats

These findings should be interpreted in the context of several caveats. First, although this was a single-site study, many participants underwent imaging on different scanners during follow-up, as is commonly in longitudinal studies over many years. Despite that, the pipelines yielded broadly similar regional patterns of disease-related metabolic change, supporting the consistency of the findings under real-world acquisition conditions. Second, we did not apply partial volume correction, and progressive atrophy may contribute to the apparent metabolic decline observed in the AD and DLB spectra (Kantarci et al., 2022; Mak et al., 2015; Nedelska et al., 2015). Moreover, partial volume correction methods themselves differ in some of their assumptions and consequently affect key conclusions (Greve et al., 2016; Schwarz et al., 2019). For example, our group demonstrated that for serial amyloid PET, the geometric transfer matrix correction worsened relative precision compared with two-compartment, three-compartment, or uncorrected approaches, and longitudinally stabilized processing did not offset this penalty (Schwarz et al., 2019). How partial volume correction interacts with the individual components of longitudinal pipelines therefore warrants separate evaluation and is beyond the scope of this technical report. Third, diagnoses were based on clinical consensus criteria rather than neuropathological confirmation. Given the frequency of mixed co-pathology in both DLB and AD (Irwin & Hurtig, 2018), and that co-pathology influences neurodegenerative change in each (Collij et al., 2024; Coughlin et al., 2020; Mak et al., 2024, 2025; Nedelska et al., 2015; Tosun et al., 2024), our AD and DLB spectra likely encompass a degree of co-pathology and therefore heterogeneity in both the spatial topography and rate of metabolic decline. We mitigated this by comparing measurement precision in CU participants, in whom disease-related heterogeneity was expected to be lower. Nevertheless, CU-derived variance and relative sample-size estimates are not pure measures of technical error and may not transfer directly to symptomatic groups.

## Conclusions

To summarize, we compared cross-sectional and longitudinal implementations of FreeSurfer and MCALT for regional FDG-PET quantification over time. All four streams produced highly concordant SUVRs, slopes, and regional effect estimates. In other words, pipeline choice had little bearing on delineating robust, spatially extensive effects such as those across the AD spectrum. Pipeline differences were more apparent where effects were weakest, as in the DLB spectrum and MCI-LB, offering actionable guidance for pipeline selection in trials targeting early neurodegenerative change. MCALT Longitudinal showed the lowest residual variability and lower estimated sample-size requirements, suggesting a particular value in pipeline designs that attempt to stabilize the PET component across time, not only the MRI component.

## ACKNOWLEDGMENTS

We thank the patients and their family members for participating in this research.

## ETHICS STATEMENT

The parent Mayo Clinic Study of Aging and Alzheimer’s Disease Research Center studies received approval from the Mayo Clinic Institutional Review Board; the Mayo Clinic Study of Aging also received approval from the Olmsted Medical Center Institutional Review Board. Written informed consent was obtained from participants or their legally authorized representatives.

## DATA AVAILABILITY

Data from the Mayo Clinic Study of Aging and the Mayo Clinic Alzheimer’s Disease Research Center may be requested by qualified researchers through Mayo Clinic’s established data-sharing process. Access is subject to eligibility review and applicable data-sharing agreements. The MCALT templates, atlases, and SPM12 T1-weighted processing code are publicly available through NITRC (https://www.nitrc.org/projects/mcalt/).

## REFERENCES

Alexander, G. E., Chen, K., Pietrini, P., Rapoport, S. I., & Reiman, E. M. (2002). Longitudinal PET Evaluation of Cerebral Metabolic Decline in Dementia: A Potential Outcome Measure in Alzheimer’s Disease Treatment Studies. The American Journal of Psychiatry, 159(5), 738–745. 10.1176/appi.ajp.159.5.738

Almeida, F. C., Santos, A., Jesus, T., Coelho, A., Quintas-Neves, M., Gauthreaux, K., Mock, C. N., Kukull, W. A., Crary, J. F., & Oliveira, T. G. (2025). Lewy body co-pathology in Alzheimer’s disease and primary age-related tauopathy contributes to differential neuropathological, cognitive, and brain atrophy patterns. Alzheimer’s & Dementia: The Journal of the Alzheimer’s Association, 21(1), e14191. 10.1002/alz.14191

Ard, M. C., & Edland, S. D. (2011). Power calculations for clinical trials in Alzheimer’s disease. Journal of Alzheimer’s Disease: JAD, 26 Suppl 3(Suppl 3), 369–377. 10.3233/JAD-2011-0062

Armstrong, R. A., Cairns, N. J., & Lantos, P. L. (1998). The spatial patterns of Lewy bodies, senile plaques, and neurofibrillary tangles in dementia with Lewy bodies. Experimental Neurology, 150(1), 122–127. 10.1006/exnr.1997.6761

Avants, B. B., Yushkevich, P., Pluta, J., Minkoff, D., Korczykowski, M., Detre, J., & Gee, J. C. (2010). The Optimal Template Effect in Hippocampus Studies of Diseased Populations. NeuroImage, 49(3), 2457. 10.1016/j.neuroimage.2009.09.062

Bollack, A., Pemberton, H. G., Collij, L. E., Markiewicz, P., Cash, D. M., Farrar, G., Barkhof, F., & Consortium, on behalf on the A. (2023). Longitudinal amyloid and tau PET imaging in Alzheimer’s disease: A systematic review of methodologies and factors affecting quantification. Alzheimer’s & Dementia, 19(11), 5232–5252. 10.1002/alz.13158

Cash, D. M., Frost, C., Iheme, L. O., Ünay, D., Kandemir, M., Fripp, J., Salvado, O., Bourgeat, P., Reuter, M., Fischl, B., Lorenzi, M., Frisoni, G. B., Pennec, X., Pierson, R. K., Gunter, J. L., Senjem, M. L., Jack, C. R., Guizard, N., Fonov, V. S., … Ourselin, S. (2015). Assessing atrophy measurement techniques in dementia: Results from the MIRIAD atrophy challenge. Neuroimage, 123, 149–164. 10.1016/j.neuroimage.2015.07.087

Collij, L. E., Mastenbroek, S. E., Mattsson-Carlgren, N., Strandberg, O., Smith, R., Janelidze, S., Palmqvist, S., Ossenkoppele, R., & Hansson, O. (2024). Lewy body pathology exacerbates brain hypometabolism and cognitive decline in Alzheimer’s disease. Nature Communications, 15(1), 8061. 10.1038/s41467-024-52299-1

Coughlin, D. G., Hurtig, H., & Irwin, D. J. (2020). Pathological Influences on Clinical Heterogeneity in Lewy Body Diseases. Movement Disorders : Official Journal of the Movement Disorder Society, 35(1), 5–19. 10.1002/mds.27867

Diaz-Galvan, P., Miyagawa, T., Przybelski, S. A., Lesnick, T. G., Senjem, M. L., Jack, C. R., Forsberg, L. K., Min, H.-K., St Louis, E. K., Savica, R., Fields, J. A., Benarroch, E. E., Lowe, V., Petersen, R. C., Boeve, B. F., & Kantarci, K. (2023). Brain glucose metabolism and nigrostriatal degeneration in isolated rapid eye movement sleep behaviour disorder. Brain Communications, 5(1), fcad021. 10.1093/braincomms/fcad021

Farrell, M. E., Chen, X., Rundle, M. M., Chan, M. Y., Wig, G. S., & Park, D. C. (2018). Regional amyloid accumulation and cognitive decline in initially amyloid-negative adults. Neurology, 91(19), e1809–e1821. 10.1212/WNL.0000000000006469

Ferreira, D., Przybelski, S. A., Lesnick, T. G., Diaz-Galvan, P., Schwarz, C. G., Murray, M. M., Dickson, D. W., Nguyen, A., Reichard, R. R., Senjem, M. L., Gunter, J. L., Jack, C. R., Jr, Min, P. H., Jain, M. K., Miyagawa, T., Forsberg, L. K., Fields, J. A., Savica, R., Graff-Radford, J., … Kantarci, K. (2025). Longitudinal FDG-PET Metabolic Change Along the Lewy Body Continuum. JAMA Neurology, 82(3), 285–294. 10.1001/jamaneurol.2024.4643

Fujishiro, H., Iseki, E., Murayama, N., Yamamoto, R., Higashi, S., Kasanuki, K., Suzuki, M., Arai, H., & Sato, K. (2010). Diffuse occipital hypometabolism on [18 F]-FDG PET scans in patients with idiopathic REM sleep behavior disorder: Prodromal dementia with Lewy bodies? Psychogeriatrics: The Official Journal of the Japanese Psychogeriatric Society, 10(3), 144–152. 10.1111/j.1479-8301.2010.00325.x

Gray, K. R., Wolz, R., Heckemann, R. A., Aljabar, P., Hammers, A., & Rueckert, D. (2012). Multi-region analysis of longitudinal FDG-PET for the classification of Alzheimer’s disease. Neuroimage, 60(1), 221–229. 10.1016/j.neuroimage.2011.12.071

Greve, D. N., Salat, D. H., Bowen, S. L., Izquierdo-Garcia, D., Schultz, A. P., Catana, C., Becker, J. A., Svarer, C., Knudsen, G. M., Sperling, R. A., & Johnson, K. A. (2016). Different partial volume correction methods lead to different conclusions: An 18F-FDG-PET study of aging. NeuroImage, 132, 334–343. 10.1016/j.neuroimage.2016.02.042

Groot, C., Risacher, S. L., Chen, J. Q. A., Dicks, E., Saykin, A. J., Mac Donald, C. L., Mez, J., Trittschuh, E. H., Mukherjee, S., Barkhof, F., Scheltens, P., van der Flier, W. M., Ossenkoppele, R., & Crane, P. K. (2021). Differential trajectories of hypometabolism across cognitively-defined Alzheimer’s disease subgroups. NeuroImage : Clinical, 31, 102725. 10.1016/j.nicl.2021.102725

Harrison, T. M., La Joie, R., Maass, A., Baker, S. L., Swinnerton, K., Fenton, L., Mellinger, T. J., Edwards, L., Pham, J., Miller, B. L., Rabinovici, G. D., & Jagust, W. J. (2019). Longitudinal tau accumulation and atrophy in aging and alzheimer disease. Annals of Neurology, 85(2), 229–240. 10.1002/ana.25406

Hedges, E. P., Dimitrov, M., Zahid, U., Brito Vega, B., Si, S., Dickson, H., McGuire, P., Williams, S., Barker, G. J., & Kempton, M. J. (2022). Reliability of structural MRI measurements: The effects of scan session, head tilt, inter-scan interval, acquisition sequence, FreeSurfer version and processing stream. Neuroimage, 246, 118751. 10.1016/j.neuroimage.2021.118751

Iglesias, J. E., Van Leemput, K., Bhatt, P., Casillas, C., Dutt, S., Schuff, N., Truran-Sacrey, D., Boxer, A., Fischl, B., & Alzheimer’s Disease Neuroimaging Initiative. (2015). Bayesian segmentation of brainstem structures in MRI. NeuroImage, 113, 184–195. 10.1016/j.neuroimage.2015.02.065

Irwin, D. J., & Hurtig, H. I. (2018). The Contribution of Tau, Amyloid-Beta and Alpha-Synuclein Pathology to Dementia in Lewy Body Disorders. Journal of Alzheimer’s Disease & Parkinsonism, 8(4), 444. 10.4172/2161-0460.1000444

Kantarci, K., Boeve, B. F., Przybelski, S. A., Lesnick, T. G., Chen, Q., Fields, J., Schwarz, C. G., Senjem, M. L., Gunte, J. L., Jack, C. R., Min, P., Jain, M., Miyagawa, T., Savica, R., Graff-Radford, J., Botha, H., Jones, D. T., Knopman, D. S., Graff-Radford, N., … Lowe, V. J. (2021). FDG PET metabolic signatures distinguishing prodromal DLB and prodromal AD. NeuroImage: Clinical, 31, 102754. 10.1016/j.nicl.2021.102754

Kantarci, K., Nedelska, Z., Chen, Q., Senjem, M. L., Schwarz, C. G., Gunter, J. L., Przybelski, S. A., Lesnick, T. G., Kremers, W. K., Fields, J. A., Graff-Radford, J., Savica, R., Jones, D., Botha, H., Knopman, D. S., Lowe, V., Graff-Radford, N. R., Murray, M. M., Dickson, D. W., … Boeve, B. F. (2022). Longitudinal atrophy in prodromal dementia with Lewy bodies points to cholinergic degeneration. Brain Communications, 4(2), fcac013. 10.1093/braincomms/fcac013

Kemppainen, N. M., Scheinin, N. M., Koivunen, J., Johansson, J., Toivonen, J. T., Någren, K., Rokka, J., Karrasch, M., Parkkola, R., & Rinne, J. O. (2014). Five-year follow-up of 11C-PIB uptake in Alzheimer’s disease and MCI. European Journal of Nuclear Medicine and Molecular Imaging, 41(2), 283–289. 10.1007/s00259-013-2562-0

Klein, A., & Tourville, J. (2012). 101 Labeled Brain Images and a Consistent Human Cortical Labeling Protocol. Frontiers in Neuroscience, 6. 10.3389/fnins.2012.00171

Lagarde, J., Olivieri, P., Tonietto, M., Rodrigo, S., Gervais, P., Caillé, F., Moussion, M., Bottlaender, M., & Sarazin, M. (2023). Could tau-PET imaging contribute to a better understanding of the different patterns of clinical progression in Alzheimer’s disease? A 2-year longitudinal study. Alzheimer’s Research & Therapy, 15, 91. 10.1186/s13195-023-01237-2

Landau, S. M., Harvey, D., Madison, C. M., Koeppe, R. A., Reiman, E. M., Foster, N. L., Weiner, M. W., Jagust, W. J., & Alzheimer’s Disease Neuroimaging Initiative. (2011). Associations between cognitive, functional, and FDG-PET measures of decline in AD and MCI. Neurobiology of Aging, 32(7), 1207–1218. 10.1016/j.neurobiolaging.2009.07.002

Lichter, D. G., & Hershey, L. A. (2023). Proposal to Add FDG-PET as an Outcome Measure for Clinical Trials in Patients With Prodromal Lewy Body Dementia. Neurology, 101(15), 666–667. 10.1212/WNL.0000000000207498

Mak, E., Bickerton, A., Padilla, C., Walpert, M. J., Annus, T., Wilson, L. R., Hong, Y. T., Fryer, T. D., Coles, J. P., Aigbirhio, F. I., Christian, B. T., Handen, B. L., Klunk, W. E., Menon, D. K., Nestor, P. J., Zaman, S. H., & Holland, A. J. (2019). Longitudinal trajectories of amyloid deposition, cortical thickness, and tau in Down syndrome: A deep-phenotyping case report. Alzheimer’s & Dementia : Diagnosis, Assessment & Disease Monitoring, 11, 654–658. 10.1016/j.dadm.2019.04.006

Mak, E., Przybelski, S. A., Wiste, H. J., Fought, A. J., Schwarz, C. G., Senjem, M. L., Jack, C. R., Lowe, V. J., Petersen, R. C., Boeve, B. F., O’Brien, J. T., Kantarci, K., & Alzheimer’s Disease Neuroimaging Initiative. (2025). Influence of alpha-synuclein on glucose metabolism in Alzheimer’s disease continuum: Analyses of α-synuclein seed amplification assay and FDG-PET. Alzheimer’s & Dementia: The Journal of the Alzheimer’s Association, 21(2), e14571. 10.1002/alz.14571

Mak, E., Reid, R. I., Przybelski, S. A., Lesnick, T. G., Schwarz, C. G., Senjem, M. L., Raghavan, S., Vemuri, P., Jack, C. R., Min, H. K., Jain, M. K., Miyagawa, T., Forsberg, L. K., Fields, J. A., Savica, R., Graff-Radford, J., Jones, D. T., Botha, H., St Louis, E. K., … Kantarci, K. (2024). Influences of amyloid-β and tau on white matter neurite alterations in dementia with Lewy bodies. NPJ Parkinson’s Disease, 10(1), 76. 10.1038/s41531-024-00684-4

Mak, E., Su, L., Williams, G. B., Watson, R., Firbank, M. J., Blamire, A. M., & O’Brien, J. T. (2015). Progressive cortical thinning and subcortical atrophy in dementia with Lewy bodies and Alzheimer’s disease. Neurobiology of Aging, 36(4), 1743–1750. 10.1016/j.neurobiolaging.2014.12.038

Matthews, D. C., Ritter, A., Thomas, R. G., Andrews, R. D., Lukic, A. S., Revta, C., Kinney, J. W., Tousi, B., Leverenz, J. B., Fillit, H., Zhong, K., Feldman, H. H., & Cummings, J. (2021). Rasagiline effects on glucose metabolism, cognition, and tau in Alzheimer’s dementia. Alzheimer’s & Dementia, 7(1), e12106. 10.1002/trc2.12106

McKeith, I. G., Boeve, B. F., Dickson, D. W., Halliday, G., Taylor, J.-P., Weintraub, D., Aarsland, D., Galvin, J., Attems, J., Ballard, C. G., Bayston, A., Beach, T. G., Blanc, F., Bohnen, N., Bonanni, L., Bras, J., Brundin, P., Burn, D., Chen-Plotkin, A., … Kosaka, K. (2017). Diagnosis and management of dementia with Lewy bodies: Fourth consensus report of the DLB Consortium. Neurology, 89(1), 88–100. 10.1212/WNL.0000000000004058

McKeith, I. G., Ferman, T. J., Thomas, A. J., Blanc, F., Boeve, B. F., Fujishiro, H., Kantarci, K., Muscio, C., O’Brien, J. T., Postuma, R. B., Aarsland, D., Ballard, C., Bonanni, L., Donaghy, P., Emre, M., Galvin, J. E., Galasko, D., Goldman, J. G., Gomperts, S. N., … Tiraboschi, P. (2020). Research criteria for the diagnosis of prodromal dementia with Lewy bodies. Neurology, 94(17), 743–755. 10.1212/WNL.0000000000009323

McKhann, G. M., Knopman, D. S., Chertkow, H., Hyman, B. T., Jack, C. R., Kawas, C. H., Klunk, W. E., Koroshetz, W. J., Manly, J. J., Mayeux, R., Mohs, R. C., Morris, J. C., Rossor, M. N., Scheltens, P., Carrillo, M. C., Thies, B., Weintraub, S., & Phelps, C. H. (2011). The diagnosis of dementia due to Alzheimer’s disease: Recommendations from the National Institute on Aging-Alzheimer’s Association workgroups on diagnostic guidelines for Alzheimer’s disease. Alzheimer’s & Dementia : The Journal of the Alzheimer’s Association, 7(3), 263–269. 10.1016/j.jalz.2011.03.005

Minoshima, S., Cross, D., Thientunyakit, T., Foster, N. L., & Drzezga, A. (2022). 18F-FDG PET Imaging in Neurodegenerative Dementing Disorders: Insights into Subtype Classification, Emerging Disease Categories, and Mixed Dementia with Copathologies. Journal of Nuclear Medicine, 63(Supplement 1), 2S–12S. 10.2967/jnumed.121.263194

Nedelska, Z., Ferman, T. J., Boeve, B. F., Przybelski, S. A., Lesnick, T. G., Murray, M. E., Gunter, J. L., Senjem, M. L., Vemuri, P., Smith, G. E., Geda, Y. E., Graff-Radford, J., Knopman, D. S., Petersen, R. C., Parisi, J. E., Dickson, D. W., Jack, C. R., & Kantarci, K. (2015). Pattern of brain atrophy rates in autopsy-confirmed dementia with Lewy bodies. Neurobiology of Aging, 36(1), 452–461. 10.1016/j.neurobiolaging.2014.07.005

Petersen, R. C. (2004). Mild cognitive impairment as a diagnostic entity. Journal of Internal Medicine, 256(3), 183–194. 10.1111/j.1365-2796.2004.01388.x

Petersen, R. C., Aisen, P., Boeve, B. F., Geda, Y. E., Ivnik, R. J., Knopman, D. S., Mielke, M., Pankratz, V. S., Roberts, R., Rocca, W. A., Weigand, S., Weiner, M., Wiste, H., & Jack, C. R. (2013). Mild cognitive impairment due to Alzheimer disease in the community. Annals of Neurology, 74(2), 199–208. 10.1002/ana.23931

Reuter, M., & Fischl, B. (2011). Avoiding asymmetry-induced bias in longitudinal image processing. NeuroImage, 57(1), 19–21. 10.1016/j.neuroimage.2011.02.076

Reuter, M., Schmansky, N. J., Rosas, H. D., & Fischl, B. (2012). Within-subject template estimation for unbiased longitudinal image analysis. Neuroimage, 61(4), 1402–1418. 10.1016/j.neuroimage.2012.02.084

Roberts, R. O., Geda, Y. E., Knopman, D. S., Cha, R. H., Pankratz, V. S., Boeve, B. F., Ivnik, R. J., Tangalos, E. G., Petersen, R. C., & Rocca, W. A. (2008). The Mayo Clinic Study of Aging: Design and sampling, participation, baseline measures and sample characteristics. Neuroepidemiology, 30(1), 58–69. 10.1159/000115751

Robinson, J. L., Lee, E. B., Xie, S. X., Rennert, L., Suh, E., Bredenberg, C., Caswell, C., Van Deerlin, V. M., Yan, N., Yousef, A., Hurtig, H. I., Siderowf, A., Grossman, M., McMillan, C. T., Miller, B., Duda, J. E., Irwin, D. J., Wolk, D., Elman, L., … Trojanowski, J. Q. (2018). Neurodegenerative disease concomitant proteinopathies are prevalent, age-related and APOE4-associated. Brain: A Journal of Neurology, 141(7), 2181–2193. 10.1093/brain/awy146

Rusinek, H., Bokacheva, L., Chen, H., Masurkar, A., Osorio, R., Betensky, R., Vedvyas, A., Chodosh, J., Shao, Y., Shepherd, T., Marsh, K., & Wisniewski, T. (2026). Test-retest reliability of FreeSurfer measures of neurodegeneration. NeuroImage, 333, 121920. 10.1016/j.neuroimage.2026.121920

Schwarz, C. G., Gunter, J. L., Lowe, V. J., Weigand, S., Vemuri, P., Senjem, M. L., Petersen, R. C., Knopman, D. S., & Jack, C. R. (2019). A Comparison of Partial Volume Correction Techniques for Measuring Change in Serial Amyloid PET SUVR. Journal of Alzheimer’s Disease, 67(1), 181–195. 10.3233/JAD-180749

Schwarz, C. G., Gunter, J. L., Ward, C. P., Vemuri, P., Senjem, M. L., Wiste, H. J., Petersen, R. C., Knopman, D. S., & Jack, C. R. (2017). THE MAYO CLINIC ADULT LIFE SPAN TEMPLATE: BETTER QUANTIFICATION ACROSS THE LIFE SPAN. Alzheimer’s & Dementia, 13, P93–P94. 10.1016/j.jalz.2017.06.1071.

Schwarz, C. G., Jones, D. T., Gunter, J. L., Lowe, V. J., Vemuri, P., Senjem, M. L., Petersen, R. C., Knopman, D. S., & Jack, C. R. (2017). Contributions of imprecision in PET-MRI rigid registration to imprecision in amyloid PET SUVR measurements. Human Brain Mapping, 38(7), 3323–3336. 10.1002/hbm.23622

Schwarz, C. G., Senjem, M. L., Gunter, J. L., Tosakulwong, N., Weigand, S. D., Kemp, B. J., Spychalla, A. J., Vemuri, P., Petersen, R. C., Lowe, V. J., & Jack, C. R. (2017). Optimizing PiB-PET SUVR Change-Over-Time Measurement by a large-scale analysis of Longitudinal Reliability, Plausibility, Separability, and Correlation with MMSE. NeuroImage, 144(Pt A), 113–127. 10.1016/j.neuroimage.2016.08.056

Schwarz, C. G., Therneau, T. M., Weigand, S. D., Gunter, J. L., Lowe, V. J., Przybelski, S. A., Senjem, M. L., Botha, H., Vemuri, P., Kantarci, K., Boeve, B. F., Whitwell, J. L., Josephs, K. A., Petersen, R. C., Knopman, D. S., & Jack, C. R. (2021). Selecting software pipelines for change in flortaucipir SUVR: Balancing repeatability and group separation. NeuroImage, 238, 118259. 10.1016/j.neuroimage.2021.118259

Skyles, T., Bouchal, S. M., Giarratana, A., Wengler, J., Hart, I., Greig, E., Singh, H., Huang, S. S., Martinez, F., Nguyen, B., Shin, C. H., Yang, M., Parent, E., Robb, W. H., Franceschi, A. M., Burkett, B., Johnson, D., & Koran, M. E. (2026). PET Imaging in Alzheimer Disease in the Era of Antiamyloid Therapy in the United States: Clinical Utility, Quantification, and Policy Landscape. Journal of Nuclear Medicine Technology. 10.2967/jnmt.125.271835

Smith, R., Strandberg, O., Mattsson-Carlgren, N., Leuzy, A., Palmqvist, S., Pontecorvo, M. J., Devous, M. D., Ossenkoppele, R., & Hansson, O. (2020). The accumulation rate of tau aggregates is higher in females and younger amyloid-positive subjects. Brain, 143(12), 3805–3815. 10.1093/brain/awaa327

Thientunyakit, T., Muangpaisan, W., & Minoshima, S. (2025). 18F-FDG PET for Dementia Evaluation: Co-pathologies, New Diseases, and Its Roles in the Era of Antiamyloid Treatment. Seminars in Nuclear Medicine, CNS, 55(4), 526–537. 10.1053/j.semnuclmed.2025.04.007

Tosun, D., Hausle, Z., Iwaki, H., Thropp, P., Lamoureux, J., Lee, E. B., MacLeod, K., McEvoy, S., Nalls, M., Perrin, R. J., Saykin, A. J., Shaw, L. M., Singleton, A. B., Lebovitz, R., Weiner, M. W., Blauwendraat, C., & Alzheimer’s Disease Neuroimaging Initiative. (2024). A cross-sectional study of α-synuclein seed amplification assay in Alzheimer’s disease neuroimaging initiative: Prevalence and associations with Alzheimer’s disease biomarkers and cognitive function. Alzheimer’s & Dementia: The Journal of the Alzheimer’s Association, 20(8), 5114–5131. 10.1002/alz.13858

Tustison, N. J., Holbrook, A. J., Avants, B. B., Roberts, J. M., Cook, P. A., Reagh, Z. M., Duda, J. T., Stone, J. R., Gillen, D. L., & Yassa, M. A. (2019). Longitudinal Mapping of Cortical Thickness Measurements: An Alzheimer’s Disease Neuroimaging Initiative-Based Evaluation Study. Journal of Alzheimer’s Disease, 71(1), 165–183. 10.3233/JAD-190283

Tzimopoulou, S., Cunningham, V. J., Nichols, T. E., Searle, G., Bird, N. P., Mistry, P., Dixon, I. J., Hallett, W. A., Whitcher, B., Brown, A. P., Zvartau-Hind, M., Lotay, N., Lai, R. Y. K., Castiglia, M., Jeter, B., Matthews, J. C., Chen, K., Bandy, D., Reiman, E. M., … Matthews, P. M. (2010). A multi-center randomized proof-of-concept clinical trial applying [^18^F]FDG-PET for evaluation of metabolic therapy with rosiglitazone XR in mild to moderate Alzheimer’s disease. Journal of Alzheimer’s Disease: JAD, 22(4), 1241–1256. 10.3233/JAD-2010-100939

Uchikado, H., Lin, W.-L., DeLucia, M. W., & Dickson, D. W. (2006). Alzheimer Disease With Amygdala Lewy Bodies: A Distinct Form of α-Synucleinopathy. Journal of Neuropathology and Experimental Neurology, 65(7), 685–697. 10.1097/01.jnen.0000225908.90052.07

van Alphen, J. L., Pozzi, F. E., Booij, J., Barkhof, F., Ten Kate, M., Teunissen, C. E., van der Flier, W. M., & Lemstra, A. W. (2026). Longitudinal biomarkers in dementia with Lewy bodies: A systematic review and meta-analysis. Clinical Parkinsonism & Related Disorders, 15, 100470. 10.1016/j.prdoa.2026.100470

van Dyck, C. H., Nygaard, H. B., Chen, K., Donohue, M. C., Raman, R., Rissman, R. A., Brewer, J. B., Koeppe, R. A., Chow, T. W., Rafii, M. S., Gessert, D., Choi, J., Turner, R. S., Kaye, J. A., Gale, S. A., Reiman, E. M., Aisen, P. S., & Strittmatter, S. M. (2019). Effect of AZD0530 on Cerebral Metabolic Decline in Alzheimer Disease: A Randomized Clinical Trial. JAMA Neurology, 76(10), 1219–1229. 10.1001/jamaneurol.2019.2050

Vemuri, P., Senjem, M. L., Gunter, J. L., Lundt, E. S., Tosakulwong, N., Weigand, S. D., Borowski, B. J., Bernstein, M. A., Zuk, S. M., Lowe, V. J., Knopman, D. S., Petersen, R. C., Fox, N. C., Thompson, P. M., Weiner, M. W., Jack, C. R., & Alzheimer’s Disease Neuroimaging Initiative. (2015). Accelerated vs. Unaccelerated serial MRI based TBM-SyN measurements for clinical trials in Alzheimer’s disease. NeuroImage, 113, 61–69. 10.1016/j.neuroimage.2015.03.026

Villain, N., Chételat, G., Grassiot, B., Bourgeat, P., Jones, G., Ellis, K. A., Ames, D., Martins, R. N., Eustache, F., Salvado, O., Masters, C. L., Rowe, C. C., Villemagne, V. L., & AIBL Research Group. (2012). Regional dynamics of amyloid-β deposition in healthy elderly, mild cognitive impairment and Alzheimer’s disease: A voxelwise PiB-PET longitudinal study. Brain: A Journal of Neurology, 135(Pt 7), 2126–2139. 10.1093/brain/aws125

